# Australian Study of Offspring of parents with Obsessive Compulsive & Tic Spectrum Disorders (ASOPS) protocol paper

**DOI:** 10.64898/2026.12.14.26370476

**Authors:** Anthea Stylianakis, Elizabeth A. Virakorn, Emily Wall, Weng Tong Wu, Vlasios Brakoulias, Melissa Licari, Amanda Maxwell, Zachary Studniberg, Alicia Montgomery, Jade-Jocelyne Zouki, Clare Southwell, James R John, Lulu Barker, Ghulam Muhammad Umar, Valsamma Eapen

**Author notes:** **Corresponding author**: Valsamma Eapen.

## Abstract

**Background:** Obsessive-compulsive disorder (OCD) and tic spectrum disorders (TSDs) commonly emerge during childhood or adolescence and aggregate within families. Both disorders show substantial clinical heterogeneity and may share genetic and neurobiological features. However, the factors underlying their intergenerational transmission remain unclear. The Australian Study of Offspring of Parents with Obsessive-Compulsive and Tic Spectrum Disorders (ASOPS) aims to investigate how OCD and TSDs manifest across generations and to identify early psychological, behavioural, familial, genetic, and neurobiological factors associated with risk and resilience.

**Methods:** ASOPS is a prospective, longitudinal, multi-site family cohort study that will recruit approximately 150 families, with each family having at least one immediate family member (parents and children) with a primary diagnosis of OCD and/or a primary diagnosis of a tic disorder, and/or related Disorders (OTRDs - Obsessive Compulsive and Tic Related Disorders). Each family will include at least one biological child aged 5–17 years at baseline, with both parents and eligible siblings participating where possible. Participants will be assessed at baseline (year 0), year 2 and year 4 using structured clinical interviews, standardised questionnaires, and behavioural and cognitive assessments. Measures will examine OCD- and tic-related symptoms and traits, anxiety, emotional regulation, cognitive flexibility, sensory sensitivities, parenting stress, family relationships, and adverse and positive childhood experiences. Optional saliva samples will be collected to investigate genetic/epigenetic and inflammatory markers associated with risk and resilience.

**Discussion:** By integrating psychological, behavioural, familial, and biological data across multiple time points, ASOPS will provide a longitudinal examination of the intergenerational development of OTRDs. The study will enable investigation of clinical and developmental trajectories and potential factors associated with risk and resilience among children with a family history of these disorders. As a longitudinal Australian family cohort, ASOPS will establish a multidimensional dataset that will inform future approaches to prevention, early identification and intervention. This will support the identification of differences before diagnostic thresholds are reached and help mitigate the development of complexities and comorbidities for children and families affected by OCD, TSDs and comorbid OCD and TSDs.

**Trial registration:** Submitted to Australian New Zealand Clinical Trials Registry

## Introduction

Obsessive-compulsive disorder (OCD) and tic spectrum disorders (TSDs) are neuropsychiatric conditions that affect thoughts, behaviours, and quality of life. OCD involves frequent, unwanted thoughts, images or impulses (i.e., obsessions) typically associated with repetitive behaviours or mental acts (i.e., compulsions) aimed at reducing distress and/or avoiding a feared outcome. In contrast, TSDs are characterised by involuntary, repetitive movements, or sounds (1). Both disorders are among the most debilitating and costly mental health conditions (2–4), with symptoms commonly emerging during childhood or adolescence and potentially persisting across the lifespan (5–7). There is remarkable co-occurrence between those with OCD and TSDs, with a prevalence of around 40-60% (8). There is also significant overlap between both OCD and TSDs and other neurodevelopmental conditions such as Attention Deficit/Hyperactivity Disorder (ADHD) and Autism Spectrum Disorder (9) and also sub-clinical or quantitative traits of these conditions running through families (10), potentially reflecting overlapping genetic and neurobiological factors (11–13). It has been suggested that shared genetic risks resulting in pleiotropy and overlapping cortical–striato–thalamic–cortical (CSTC) circuitry could explain some of the psychiatric comorbidities seen in OTRDs (14). Given their early onset, frequent co-occurrence and familial aggregation, there is a pressing need to understand how OCD and/or TSDs present across generations. However, the factors underlying their intergenerational transmission remain unclear including whether these conditions “breed true” between parents and their offspring(s).

Furthermore, familial risk does not translate into uniform clinical presentations. Having a parent with OCD and/or TSDs increases a child’s risk of developing these conditions; however, not all children of affected parents develop clinically significant symptoms. Given that both TSDs and OCD involve involuntary and/or repetitive behaviours, their clinical presentations may overlap (15). Yet, both disorders are clinically heterogeneous, with considerable variation in symptom presentation. In OCD, this heterogeneity can be characterised by symptom subtypes (e.g., sexual/aggressive, symmetry), ‘just right’ sensations, age of onset, level of insight, and the presence of co-occurring tic disorders. Clinical presentation may also be related to underlying genetic vulnerability, for example, greater genetic loading has been associated with earlier age of onset and a greater likelihood of co-occurring tics (16). Further, individuals with OCD may have family members who exhibit OCD symptoms below the clinical threshold (17), which may be particularly relevant when examining the early emergence and development of OCD-related phenotypes in children at familial risk. The boundaries between OCD and TSDs may also be less distinct at the symptom level, with more than half of children with OCD experiencing at least one or more tics in their lifetime without meeting clinical criteria for tic disorders (18), and sub-diagnostic Obsessive-Compulsive behaviours/repetitive behaviours are very common in those with tics (64%) (19). Together, this variation highlights the importance of examining how OCD and TSDs symptoms, traits and patterns develop and change across generations.

Variation in clinical presentations may also be preceded by early differences in behavioural, emotional, and cognitive characteristics. Recent developmental and transdiagnostic models of paediatric OCD have specifically highlighted cognitive inflexibility, emotion dysregulation, and intolerance of uncertainty as potentially relevant underlying processes (20). These processes may be reflected in different OCD symptom presentations; for example, checking and reassurance behaviours have been linked to intolerance of uncertainty, ordering and symmetry compulsions to cognitive inflexibility as well as ‘not-just-right’ and contamination-related concerns to difficulties regulating emotion, such as fear and disgust (21). Moreover, previous work has demonstrated that early behavioural rigidity and anxious traits were associated with later obsessive-compulsive symptoms (22), while behavioural inflexibility and impulsivity have been associated with explosive outbursts among youth with TSDs (23). Further, children with OCD have been shown to have altered cognitive flexibility and frontal-cortical activation in paediatric OCD, compared to healthy controls (24). Although there is limited evidence in paediatric populations, examining these early characteristics longitudinally in children with a family history of OCD and/or TSDs may help with identifying factors associated with subsequent risk and developmental trajectories. Importantly, these child-level characteristics occur within a broader familial context, highlighting the need to consider caregiver mental health and the family environment alongside individual vulnerabilities.

Caregiver mental health represents one potentially important component of this familial context. Indeed, poor caregiver mental health and high caregiver burden have been associated with an elevated risk of mental health disorders in children (25). In fact, children of parents with mental illness are two to three times more likely to develop any mental health disorder compared to children of unaffected parents (26–28). This is a major challenge given that 7.2% of children under the age of 18 years old are reported to have a primary caregiver with poor mental health (29). Poor parental mental health may also affect the home environment, which may be one factor mediating the risk between poor caregiver mental health and elevated risk of mental health disorders in children. Indeed, past research demonstrates that individuals adopted into families with more favourable home conditions were at lower risk of developing a psychiatric disorder than siblings who remained in their biological homes (30). Further, children exposed to adverse childhood experiences, such as abuse and household dysfunction, may develop maladaptive coping strategies and have an increased risk of physical and psychological conditions in adulthood (31–33). Together, these findings highlight the potential importance of caregiver wellbeing and the family environment in shaping children’s mental health outcomes, supporting their consideration when examining familial risk for OCD and TSDs.

Without adequate support, affected caregivers and their children may experience additional stressors that might make it increasingly difficult for caregivers to meet their child’s health and wellbeing needs (34). Additionally, Adverse and Positive Childhood Experiences (ACEs and PCEs) have been shown to increase the risk or protect against psychopathology such as obsessive-compulsive symptoms with emotional dysregulation implicated as having a mediating role (35). Further, while some studies had suggested a specific link with OCD, more recent meta-analyses found that early adversity increases the risk to broad transdiagnostic psychiatric vulnerability and not specifically OCD (36). However, the family and broader social environment may not only contribute to risk but may also help explain why some children at familial risk demonstrate greater resilience than others. The relationship between symptom severity and caregiver strain appears to be partly mediated by perceived social support (37), and child comorbidities (38), as well as family accommodation of the child’s OCD rituals (38). Together, these findings suggest that caregiver mental health, family support, and social factors should be considered alongside individual characteristics when examining differences in risk and resilience to OTRDs and related comorbidities.

Alongside these psychological and familial influences, familial aggregation also points towards the important role of biological factors. OCD and TSDs aggregate strongly in families (39, 40), with twin studies reporting higher prevalence and co-occurrence among monozygotic compared to dizygotic twins (41–44). In an Australian clinical sample of individuals with OCD, 59% (121 of 206) reported a first-degree relative with a history of OCD symptoms, and familiarity also extended to specific symptom presentations, with family histories of hoarding and of contamination/cleaning symptoms each specifically associated with the same symptoms in participants (45). A recent review identified several potential genetic loci and genes involved in TSDs and OCD, although none have been definitively identified (46). In addition, genetic studies have yet to identify a single gene responsible for OCD. Beyond genetic factors, some evidence suggests that inflammatory biomarkers (e.g., neutrophil-lymphocyte ratio) may be linked to the pathophysiology of OCD (47, 48) and TSDs (49) Further, our earlier research has shown sex-dependent differences in the phenotypic (clinical) expression of the underlying putative gene(s) with females more often presenting with OCD and males with tics and Attention Deficit Hyperactivity Disorder (ADHD) (50). However, it is presently unclear how the determinants to such differences and their presentation manifest based on sex -not only the sex of the offsprings but also the sex of the parent having these conditions. Together, these findings support genetic and biological contributions to OCD and TSDs, although they do not fully explain the variation in their development and presentation.

Despite evidence for psychological, behavioural, familial, genetic, and biological influences, it remains unclear how these factors interact over time to shape the development of OCD and TSDs in children of affected parents. In particular, the clinical phenotypes that emerge across generations, the extent to which these resemble those of their affected family members, and the factors associated with different developmental trajectories including across age, sex etc. remain poorly understood. Understanding intergenerational risk and resilience therefore requires a longitudinal, multi-method approach that examines these domains together. Longitudinal research examining these factors is particularly limited within the Australian population. To date, no study internationally has prospectively examined the intergenerational development of OCD and TSDs using such an approach. Additionally, ensuring that the research is relevant and acceptable to individuals and families with lived experience of OCD and TSDs is an important consideration in the development of ASOPS. Accordingly, components of the study will be co-designed with people with lived experience of OCD and/or TSDs and their caregivers, who will contribute their perspectives and priorities to inform the development and refinement of the study.

The primary aim of the Australian Study of Offspring of Parents with Obsessive-Compulsive and Tic Spectrum Disorders (ASOPS) is to investigate how OCD and TSDs manifest within and across generations, and to identify early psychological, behavioural, familial, genetic, and neurobiological factors associated with risk or resilience.

## Method

### Study Aims

ASOPS is a prospective longitudinal study investigating the intergenerational transmission of OCD and TSDs. We plan to identify early psychological, genetic, and neurobiological factors that indicate either risk or resilience.

Specifically, ASOPS aims to (1) Characterise intergenerational patterns by examining whether certain OCD or tic symptoms, traits, or patterns are more likely to appear in children of parents with OCD or tic disorders; (2) Identify early predictors of risk by investigating transdiagnostic behaviours, emotional traits, and cognitive styles in children (e.g., perfectionism, rigidity, anxiety) which may indicate a higher likelihood of developing OCD and/or tic disorders in the future; (3) Explore protective factors which may explain why some children with a family history remain symptom-free, focusing on possible protective influences such as temperament including self-regulation, parenting style, social support including Positive Childhood Experiences (PCEs), and coping skills; (4) Investigate biological markers through collecting saliva samples to analyse biological markers (e.g. genetic markers, markers of inflammation) linked to risk or resilience; (5) Through follow-up assessments two and four years later, ASOPS will establish a multidimensional longitudinal cohort integrating clinical, behavioural, psychological, familial, and biological data to characterise the developmental trajectories of OCD- and tic-related phenotypes. Together, the results of this study will advance our understanding of how OCD and tic disorders develop, persist, and critically, what may help prevent their onset or mitigate the development of complexities and comorbidities. The findings will have implications for early intervention and tailored supports for children at elevated risk.

### Study design

Approximately 150 families will be recruited, with at least one immediate family member (i.e., one parent or one child) having a primary diagnosis of OCD and/or TD. Each family will include at least one biological child between the ages of 5 and 17 years old at baseline. Where possible, both parents and all eligible siblings within the family will be invited to participate in the study to provide a more complete picture of familial and environmental influences.

Participants will be followed over four time points: baseline (year 0), and follow-ups at years 2 and 4. This longitudinal approach will enable the investigation of developmental trajectories across key stages of childhood and adolescence, with a particular focus on when and how symptoms of OCD, tic disorders, and related conditions emerge and change over time. At each time point, data will be collected through a combination of clinical interviews, standardised questionnaires, and behavioural assessments. These will evaluate a range of constructs including obsessive-compulsive traits, tic-related symptoms, anxiety, emotional regulation, cognitive flexibility, sensory sensitivities, parenting stress, family relationships, exposure to adverse and positive childhood experiences, and interventions received. Where appropriate, measures will be adapted based on the child’s age.

In addition to behavioural data, the study includes optional biological components. Families who consent will provide saliva samples for genetic analysis and inflammatory markers, allowing us to examine the contribution of candidate genetic markers associated with OCD and tic spectrum disorders. Participation is entirely voluntary, and families may choose to engage in selected aspects of the study, such as questionnaire-only participation or opting out of saliva sampling.

This design provides a robust framework to explore the interplay between inherited vulnerability and environmental context.

### Ethics approval

The study obtained ethics approval from the University of New South Wales Human Research Ethics Committee (HREC9820).

### Study setting

ASOPS will take place across multiple sites. Families will be recruited through outpatient clinics and mental health services affiliated with UNSW, the University of Sydney, and NSW Local Health Districts, as well as through professional networks, consumer organisations, social media platforms, relevant websites, newsletters, and community forums. Recruitment will seek to include families from metropolitan, regional, and remote areas.

### Lived-experience involvement and co-design

Led by a co-investigator (Clare Southwell) with lived-experience, individuals with lived experience of OCD and/or tic disorders, as well as family members and caregivers, will be invited to contribute through semi-structured interviews, workshops, focus groups, and online surveys. Semi-structured interviews will explore contributors’ experiences, priorities, perspectives, and understanding in relation to the study. Workshops and focus groups will provide opportunities for ongoing feedback to inform the study’s development and progress, with alternative modes of contribution, including written feedback, available where appropriate.

### Participant Characteristics

We aim to recruit 150 families, each with at least one biological child aged 5–17 years and at least one immediate family member with a current or past diagnosis of OCD and/or a TSD. For an adult participant, an immediate family member is defined as a partner or biological child diagnosed with OCD and/or a TSD, while for a child or adolescent participant, this includes a biological parent or biological sibling with OCD and/or a TSD. Where possible, both parents and all eligible siblings within the family will be invited to participate.

Adult participants must be aged 18 years or older and be the biological parent of a participating child. Adults must have a current or past diagnosis of OCD and/or a TSD, confirmed by a structured clinical interview, or belong to a family in which another immediate family member has a current or past diagnosis of OCD and/or a TSD. Child participants must be aged 5–17 years at recruitment, be the biological child of a participating parent, and have sufficient English proficiency to complete age-appropriate interviews and tasks. Children may have a history of developmental or mental health concerns provided they do not meet the study exclusion criteria.

Exclusion criteria for parents and children include a neurological condition (e.g., traumatic brain injury) that would interfere with cognitive testing; moderate-to-severe intellectual disability or global developmental delay (estimated IQ <70) that would limit valid participation in standardised assessments; severe sensory or motor impairment that would prevent completion of cognitive tasks or assessments; insufficient English proficiency; or a current acute psychiatric crisis that would make participation unsafe or ethically inappropriate at that time. Participation in saliva collection for genetic and inflammatory marker analysis requires additional informed consent and child assent where appropriate.

### Materials

Questionnaires will be completed separately by parents and children, where age-appropriate, in paper format, online via a secure REDCap database, or in person during study visits. A complete list of measures and their administration schedule is provided in Supplementary Table 1.

#### Online screening questionnaire

Participation will begin with a brief online screening questionnaire to check eligibility to partake in the study. Screening will assess whether a parent or another immediate family member has a current or past diagnosis of OCD and/or a TSD, whether at least one biological child aged 5–17 years is available and willing to participate, English proficiency, and the presence of exclusion criteria (i.e., moderate-severe intellectual disability, neurological condition, currently in an acute psychiatric crisis). The screening questionnaire will take approximately five minutes to complete.

#### Self- and parent-report measures

These measures will assess obsessive-compulsive and tic-related traits, anxiety symptoms, perfectionism, emotional regulation, attention, sensory sensitivities, family functioning, parenting stress, general wellbeing, symptoms associated with paediatric acute-onset of neuropsychiatric presentations, exposure to adverse and positive childhood experiences, a report of interventions received and out-of-pocket costs, and work costs. These measures will enable a dimensional assessment of traits associated with OCD and tic spectrum disorders, as well as related emotional, behavioural, and family characteristics (see Tables 1 and 2 for a list of self- or parent-report measures for adult and child participants).

**Table 1.** Schedule of self-report assessments and procedures for adult participants.

| **Assessment/Procedure** | **Initial Assessment** | **Follow up (year 1)** | **Follow up (year 3)** | **Follow up (year 5)** |
| **Self-report** |  |  |  |  |
|---|---|---|---|---|
| Demographic info | **X** |  |  |  |
| Obsessive Compulsive Inventory (OCI-R) (51) | **X** | **X** | **X** | **X** |
| Obsessional Beliefs Questionnaire (OBQ) | **X** |  |  |  |
| Family History Survey | **X** |  |  |  |
| McLean Screening Instrument for PBD (MSI-BPD) (52) | **X** |  |  |  |
| Autism Spectrum Quotient (AQ-10) (53) | **X** |  |  |  |
| Adult ADHD Self-Report Scale (ASRS) (54) | **X** |  |  |  |
| Parent Stress and Self-Efficacy Scale | **X** | **X** | **X** | **X** |
| Brief Family Relationship Scale (55) | **X** | **X** | **X** | **X** |
| Kessler-10 Scale (K10) (56) | **X** | **X** | **X** | **X** |
| Adverse Childhood Experiences (ACES)/Positive Childhood Experiences (PCES) (31) | **X** |  |  |  |
| Report regarding interventions received, out of pocket costs and work costs (missed/reduced work capacity) | **X** | **X** | **X** | **X** |
| Behaviour Rating Inventory of Executive Function (BRIEF) (57) | **X** | **X** | **X** | **X** |
| Cognitive Flexibility Inventory (58, 59) | **X** | **X** | **X** | **X** |
| Inhibitory function: STOP IT go/no-go task (cognitive task) | **X** | **X** | **X** | **X** |

**Table 2.**
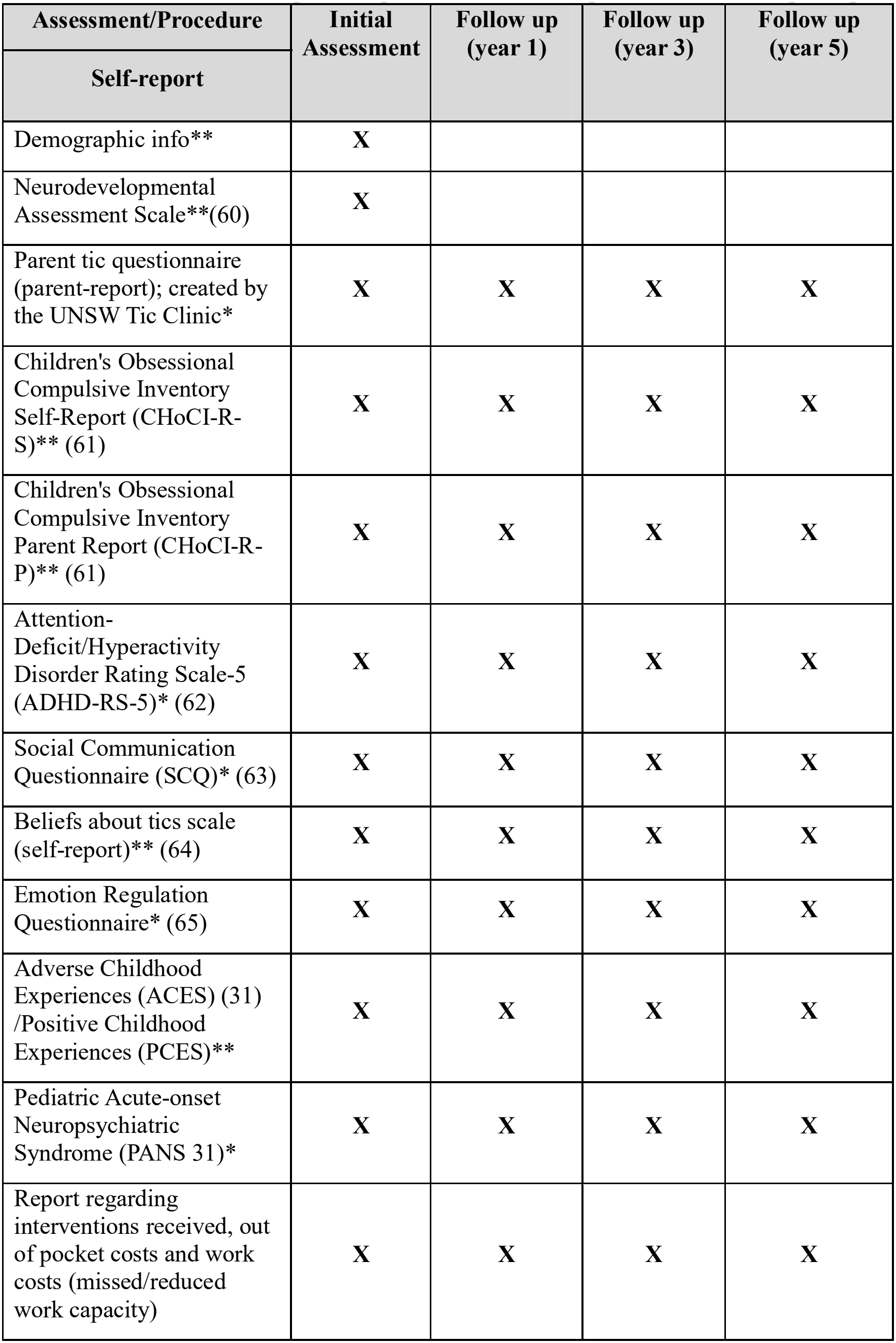
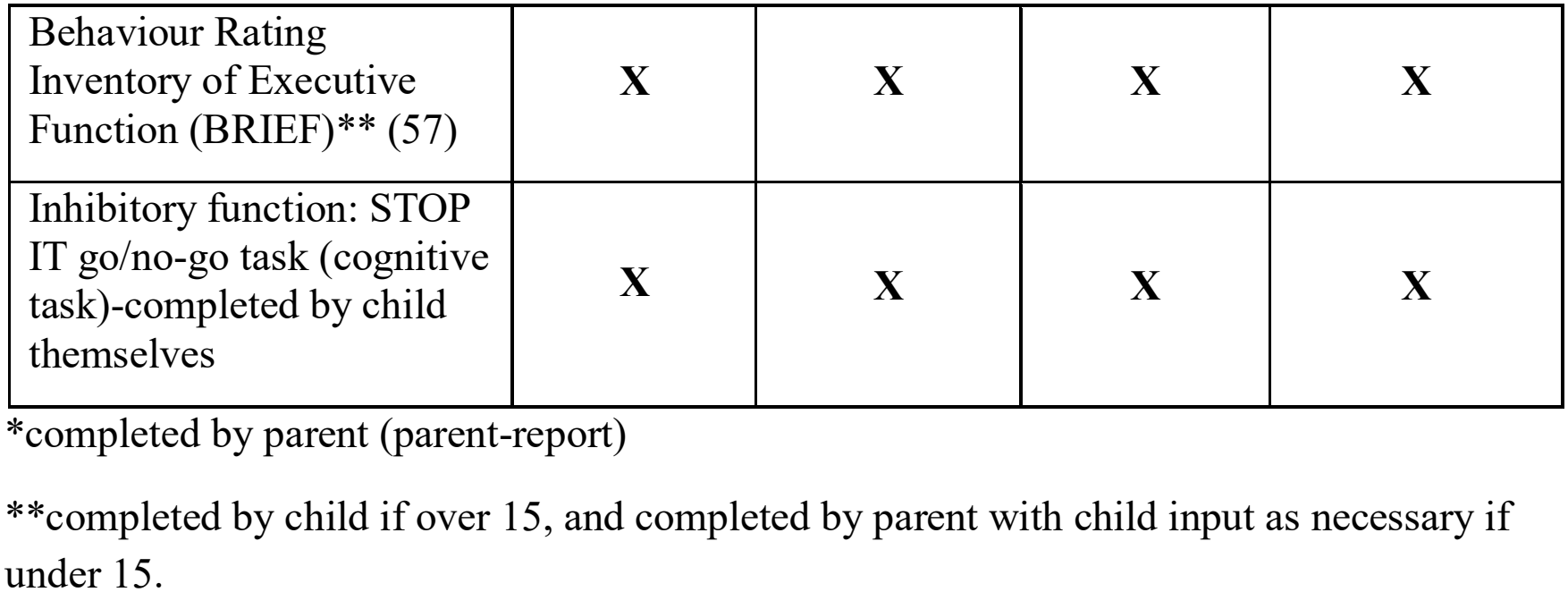
Schedule of self- and parent-report assessments and procedures for child participants.

#### Structured clinical interviews

These will be administered by trained research psychologists or clinicians to assess psychiatric diagnoses, symptom severity, and functional impairment. For adults, assessments will include the Diagnostic Interview for Anxiety, Mood, and OCD and Related Neuropsychiatric Disorders (DIAMOND; 66), Yale-Brown Obsessive-Compulsive Scale (Y-BOCS; 67), Yale Global Tic Severity Scale (YGTSS; 68), Nepean Belief Scale (NBS; 69), Sheehan Disability Scale (SDS; 70), and Clinical Global Impression (CGI; 71). For children, assessments will include the DSM-5 Diagnostic Interview Schedule for Children and Adolescents (DISCAP-5; 72), Children’s Yale-Brown Obsessive Compulsive Scale (CY-BOCS; 73), Children’s Global Assessment Scale (CGAS; 74). Please see Table 3 and 4 for a list of clinician-rated assessments for adult and child participants.

**Table 3.** Schedule of clinician-rated assessments and procedures for adult participants.

| **Assessment/Procedure** | **Initial Assessment** | **Follow up (year 1)** | **Follow up (year 3)** | **Follow up (year 5)** |
| **Clinician-rated (clinical interview)** |  |  |  |  |
|---|---|---|---|---|
| Diagnostic Interview for Anxiety, Mood and OCD and Related Neuropsychiatric Disorders (DIAMOND) (66) | **X** |  |  |  |
| Yale-Brown Obsessive-Compulsive Scale (Y-BOCS) (67) | **X** | **X** | **X** | **X** |
| Yale Global Tic Severity Scale (YGTSS) (68) | **X** |  |  |  |
| Nepean Belief Scale (69) | **X** | **X** | **X** | **X** |
| Clinical Global Impression (CGI) (71) | **X** | **X** | **X** | **X** |
| Sheehan Disability Scale (SDS) (70) | **X** | **X** | **X** | **X** |

**Table 4.** Schedule of clinician-rated assessments and procedures for child participants.

| **Assessment/Procedure** | **Initial Assessment** | **Follow up (year 1)** | **Follow up (year 3)** | **Follow up (year 5)** |
| **Clinician-rated (clinical interview)** |  |  |  |  |
|---|---|---|---|---|
| DSM-5 Diagnostic Interview Schedule for Children and Adolescents (DISCAP-5) (72) | **X** | **X** | **X** | **X** |
| Children’s Yale-Brown Obsessive-Compulsive Scale (CY-BOCS) (73) | **X** | **X** | **X** | **X** |
| Yale Global Tic Severity Scale (YGTSS) (68) | **X** | **X** | **X** | **X** |
| Children’s Global Assessment Scale (CGAS) (74) | **X** | **X** | **X** | **X** |

#### Behavioural and cognitive assessments

These will examine inhibitory control, cognitive flexibility, and executive functioning. Inhibitory control will be assessed using the STOP-IT stop-signal task (75). The Behavior Rating Inventory of Executive Function (BRIEF; 57) will be administered to adults and children, while the Cognitive Flexibility Inventory (CFI; 58) will be administered to adults. These measures will enable examination of executive functioning and related cognitive characteristics over time.

#### Saliva sample collection

Families who consent to biological sampling will provide saliva samples from participating parents and children at baseline and potentially at later time points pending funding. Samples will be collected using Oragene kits (https://www.dnagenotek.com) either in person or mailed to participants with written instructions. Participants will be instructed not to eat, drink, smoke, or chew gum for 30 minutes before collection and to gently rub their cheeks for 30 seconds before providing the sample. Saliva will be collected by spitting into a collection tube containing 2 mL of Oragene DNA liquid. The tube will then be securely closed, shaken, and maintained at room temperature (15–30°C). Participants having trouble providing a sample will be instructed to place ¼ teaspoon of white granulated sugar on their tongue before collection.

Saliva samples will be stored in a locked facility at the Liverpool Hospital Child and Adolescent Psychiatry Academic Unit until they can be analysed for genotype and inflammatory markers (specific analysis plan pending funding).

### Processes

Recruitment will begin in November 2026 through clinical, community, and online channels. Eligible families will be identified through referrals from outpatient clinics and mental health services affiliated with the University of New South Wales (UNSW), the University of Sydney, and NSW Local Health Districts, as well as professional networks, consumer organisations, OCD and tic disorder support groups, social media, relevant websites, newsletters, and community forums. We seek to include families from diverse cultural, geographical, and socioeconomic backgrounds, including metropolitan, regional, and remote areas.

#### Informed Consent

Informed consent will be obtained from participating parents or legal guardians before study procedures. Parents or legal guardians will provide consent for participants aged under 18 years, with children aged 12 years and older invited to provide written assent and younger children provided with developmentally appropriate verbal explanations. Consent will be obtained via REDCap, with opportunities for participants to ask questions, and separate consent will be sought for saliva collection. Participation is voluntary, and participants may take breaks, complete assessments across multiple settings, or decline to answer individual questions. Interviewers will be trained to recognise and respond to distress, including pausing or stopping interviews, and participants will be provided with relevant support services.

Potential participants will complete a brief online screening questionnaire before enrolment to confirm eligibility and safety (see Measures). Parents or caregivers of younger children will primarily complete the online screening and structured clinical interview on behalf of their child, with the child present and providing input as necessary. Children aged 15 years and older are expected to complete the online screening and structured clinical interview in conjunction with their parent or caregiver. Diagnostic status will subsequently be confirmed using validated structured clinical interviews conducted by trained researchers or clinicians. Where multiple children within the eligible age range are available in a family, parents will be invited to include more than one child provided that each child meets the eligibility criteria and consents or assents to participation.

Data will be collected at three time points: baseline (Year 0) and follow-up assessments at years 2 and 4. At each time point, parents and children will complete a series of structured clinical interviews, standardised questionnaires, and cognitive assessments (see Measures). Questionnaires may be completed on paper, online through REDCap, or in person. Clinical interviews may also be conducted online or in person.

### Statistical Analysis

Quantitative data from participant questionnaires, clinical assessments, and biological samples will be analysed using statistical software such as SPSS or R. Descriptive statistics will be used to summarise demographic characteristics, symptom severity, and other baseline measures. Correlations between genetic, environmental, and clinical variables will be examined to identify potential risk factors and protective influences.

Multiple linear regression analyses will be conducted to examine associations between psychological, cognitive, familial, environmental and biological factors and OCD- and tic-related outcomes, including potential risk and protective factors. Where applicable, mediation analyses may be undertaken to explore potential pathways linking relevant factors to study outcomes. Longitudinal analyses will assess changes over time in obsessive-compulsive and tic symptoms, comorbid neurodevelopmental and mental health conditions, family functioning, and cognitive flexibility and inhibition, within and between family members. Linear mixed-effects models with repeated measures nested within individuals, clustering of participants within families, will be used to analyse changes over time and identify baseline characteristics associated with subsequent symptom development, persistence or change.

Qualitative data, including open-ended survey responses, will be analysed using thematic analysis with software such as NVivo. This analysis will identify common themes relating to participant experiences, family impacts, and access to support. Data quality and completeness will be monitored throughout the study, and analyses will be conducted in accordance with a statistical analysis plan developed prior to completion of data collection.

#### Missing data

Where appropriate, missing data will be imputed using multiple imputation, depending on the extent and pattern of missingness and the assumptions underlying the imputation approach. Sensitivity analyses will be undertaken, where necessary, to assess the robustness of findings to different missing-data assumptions.

#### Sample size calculation

This study aims to recruit 150 families based on a Monte-Carlo simulation using a longitudinal mixed-effects model that reflects the ASOPS study design, including repeated assessments, covariate adjustment, and subject-level random intercepts. 1000 Monte-Carlo replications found the model to have high sensitivity to small longitudinal effects. A Group × Time interaction of Cohen’s d = 0.21 was detected with 94.9% power (95% CI: 0.933–0.962), smaller effects (d = 0.15) achieved 75.4% power, and effects of d ≥ 0.30 reached 100% power, indicating adequate power to detect small-to-moderate longitudinal differences. Given the longitudinal nature of the study, and assuming 20% attrition, an initial recruitment target of 150 families has been set to ensure that at least 120 families (≈480–600 individuals) are retained at the final follow-up, thereby preserving sufficient power for the primary analyses.

## Discussion

This protocol outlines the study design, methods and analyses that will be used to conduct the ASOPS prospective, longitudinal, multi-method family study. By assessing parents and children across psychological, behavioural, familial, and biological domains at baseline and follow-up assessments two and four years later, ASOPS aims to investigate the intergenerational patterns and development of OCD and tic disorders, as well as the factors associated with risk and resilience among children with a family history of OCD and/or tic disorders. Components of ASOPS will also be co-designed in partnership with people with lived experience of OCD and tic disorders through a lived-experience steering committee led by a lived-experience researcher. The committee will contribute to the development and refinement of relevant study components to support their acceptability and relevance to participating children and families, and the specifics of this will be detailed in a separate publication (Southwell et al., personal communication).

Several practical and operational challenges are anticipated. Participant retention is an important consideration given the five-year follow-up period, with loss to follow-up potentially reducing the data available for longitudinal analyses. The breadth of the assessment battery also presents a practical challenge. Families are asked to complete questionnaires, clinical interviews, and cognitive assessments, and the associated time commitment and fatigue may affect data collection and response quality. There is also potential for emotional discomfort when participants are asked about OCD, tics, comorbidities, family functioning, and adverse childhood experiences. Although the assessment tools are not intended to cause distress and are expected to be well tolerated, procedures have been established to minimise and manage potential distress. Participants may decline to answer individual questions, take breaks, pause an assessment, or withdraw from the study at any time without any negative impact on their clinical care. Interviewers will be trained to recognise and respond appropriately to signs of distress, including pausing or stopping an interview when necessary. Participants will also be provided with information about relevant support services, including Lifeline, Beyond Blue, Kids Helpline, and Tourette’s Australia.

Further, the optional biological component presents additional operational considerations. Saliva samples may be collected in person or mailed to participants, facilitating participation across metropolitan, regional, and remote areas. However, as saliva collection is optional, the availability of biological data may vary across the cohort, while difficulties with sample collection or delays in sample delivery may affect the availability of these data. Together with the challenges of participant retention and assessment burden, these considerations may influence the completeness of data collected across the five-year study period.

Recruiting children with a family history of OCD and/or TSDs also raises specific ethical considerations, including the potential benefits and risks of identifying OCD- and tic-related symptoms in children, and whether asking children about these symptoms could itself be harmful. These tensions have been described in familial high-risk research in other conditions, where stigma and labelling are considered the primary risks of early identification and must be balanced against the potential benefits of earlier intervention and individuals’ right to choose (76).Long-term cohort studies of children that involve genetic research have likewise highlighted the need to seek assent and consent as children mature, to protect sensitive information, and to decide in advance how individual results will be disclosed (77).Importantly, evidence from research with adolescents suggests that most young people tolerate, and often value, being asked about sensitive mental health topics, although those with poorer psychological functioning are more likely to report being upset (78). In ASOPS, these considerations will be addressed through parental consent and child assent procedures, the option to decline individual questions or study components, and interviewers trained to recognise and respond to distress, as described above.

Despite these practical and operational considerations, the longitudinal, multi-method design is an important strength of ASOPS. By following families over a five-year period and collecting psychological, behavioural, familial, and biological data, ASOPS will examine how OCD- and tic-related symptoms and traits manifest across generations and change over time. The breadth of data collected will also allow potential early predictors and protective factors to be examined alongside genetic/epigenetic and inflammatory markers, providing a more comprehensive understanding of factors associated with risk and resilience. **The integration of lived-experience co-design into the development and ongoing refinement of ASOPS is an additional strength. Involving people with lived experience of OCD and/or tic disorders and their caregivers will help ensure that relevant components of the study are informed by the experiences, priorities, and perspectives of those directly affected by these conditions.**

Together, these features position ASOPS to address an important gap in understanding the intergenerational development of OCD and tic disorders in Australia with a view to develop prevention and early intervention initiatives for at-risk children. Earlier identification of children at increased familial risk may provide opportunities for more proactive assessment and targeted support before symptoms reach the diagnostic threshold or for those reaching diagnostic status, reduce the risk of comorbidities and complexities. Findings from ASOPS may therefore contribute to future approaches to assessment, support, and intervention for affected children and families. More broadly, greater understanding of the developmental and familial nature of OCD and TSDs may also help reduce stigma surrounding these conditions and develop community awareness and clinician educational resources.

## Data Availability

Not applicable (Protocol Paper)

## List of abbreviations

ACEs: Adverse Childhood Experiences
ADHD: Attention-deficit/hyperactivity disorder
ADHD-RS-5: ADHD Rating Scale–5
AQ-10: Autism Spectrum Quotient–10
ASOPS: Australian Study of Offspring of Parents with Obsessive-Compulsive and Tic Spectrum Disorders
ASRS: Adult ADHD Self-Report Scale
BRIEF: Behavior Rating Inventory of Executive Function
CGAS: Children’s Global Assessment Scale
CGI: Clinical Global Impression
CFI: Cognitive Flexibility Inventory
CHoCI-R-P: Children’s Obsessional Compulsive Inventory – Parent Report
CHoCI-R-S: Children’s Obsessional Compulsive Inventory – Self-Report
CSTC: Cortico-striato-thalamo-cortical
CY-BOCS: Children’s Yale-Brown Obsessive-Compulsive Scale
DIAMOND: Diagnostic Interview for Anxiety, Mood, and OCD and Related Neuropsychiatric Disorders
DISCAP-5: Diagnostic Interview Schedule for Children and Adolescents – Version 5
K10: Kessler Psychological Distress Scale
MSI-BPD: McLean Screening Instrument for Borderline Personality Disorder
NBS: Nepean Belief Scale
OBQ: Obsessional Beliefs Questionnaire
OCD: Obsessive-compulsive disorder
OCI-R: Obsessive-Compulsive Inventory–Revised
OTRDs: Obsessive-compulsive and related disorders
PANS-31: Pediatric Acute-onset Neuropsychiatric Syndrome-31
PCEs: Positive Childhood Experiences
SCQ: Social Communication Questionnaire
SDS: Sheehan Disability Scale
TSDs: Tic spectrum disorders
UNSW: University of New South Wales
Y-BOCS: Yale-Brown Obsessive-Compulsive Scale
YGTSS: Yale Global Tic Severity Scale

## Declarations

## Ethics Approval and consent to participate

The study obtained ethics approval from the University of New South Wales Ethics Committee (HREC9820). The study will be conducted based on the NHMRC National Statement on ethical Conduct in Human Research (2007) and the Note for Guidance on Good Clinical Practice (CPMP/ICH-135/95).

## Consent for publication

Not Applicable

## Availability of data and materials

Not applicable

## Authors’ contributions

AS is coordinating the present study, contributed to the study design, contributed to the initial manuscript writing as well as drafts, including the final draft; EV is supporting the undertaking of this study, EV played a key role in drafting the initial manuscript and subsequent drafts, including the final manuscript; EW is supporting the undertaking of this study, and played a key role in drafting and finalising the manuscript; WW contributed substantively to the initial manuscript; VB contributed to the study design and substantively revised the final manuscript; ML contributed to the study design and substantively to the manuscript; AM contributed to study design and substantively to the final manuscript; ZS contributed to the study design and final manuscript; AM is supporting the undertaking of this study and contributed substantively to the manuscript; J-JZ contributed substantively to the manuscript; CS contributed to the design of the co-design component of the study and substantively to the manuscript; JJ contributed to the statistical analysis of the study, provided input on the study design and substantively revised the manuscript; LB is supporting the undertaking of the study and contributed substantively to the manuscript; GMU provided statistical input for this manuscript, and the study; VE is overseeing the present study, designed the study and contributed substantively to the writing of this manuscript. All authors reviewed the manuscript.

## Acknowledgements

Not applicable

## References

1. Association AP. Diagnostic and statistical manual of mental disorders: American Psychiatric Association Publishing; 2022.

2. Fernández de la Cruz L, Rydell M, Runeson B, Brander G, Rück C, D’Onofrio BM, et al. Suicide in Tourette’s and Chronic Tic Disorders. Biol Psychiatry. 2017;82(2):111–8.

3. Smith H, Fox JR, Trayner P. The lived experiences of individuals with Tourette syndrome or tic disorders: a meta-synthesis of qualitative studies. Br J Psychol. 2015;106(4):609–34.

4. Cervin M. Obsessive-Compulsive Disorder: Diagnosis, Clinical Features, Nosology, and Epidemiology. Psychiatric Clinics. 2023;46(1):1–16.

5. Bloch MH, Peterson BS, Scahill L, Otka J, Katsovich L, Zhang H, et al. Adulthood outcome of tic and obsessive-compulsive symptom severity in children with Tourette syndrome. Arch Pediatr Adolesc Med. 2006;160(1):65–9.

6. Ruscio AM, Stein DJ, Chiu WT, Kessler RC. The epidemiology of obsessive-compulsive disorder in the National Comorbidity Survey Replication. Mol Psychiatry. 2010;15(1):53–63.

7. Albert U, Manchia M, Tortorella A, Volpe U, Rosso G, Carpiniello B, et al. Admixture analysis of age at symptom onset and age at disorder onset in a large sample of patients with obsessive-compulsive disorder. J Affect Disord. 2015;187:188–96.

8. Robertson MM, Eapen V, Singer HS, Martino D, Scharf JM, Paschou P, et al. Gilles de la Tourette syndrome. Nat Rev Dis Primers. 2017;3:16097.

9. Huisman-van Dijk HM, Schoot Rvd, Rijkeboer MM, Mathews CA, Cath DC. The relationship between tics, OC, ADHD and autism symptoms: A cross-disorder symptom analysis in Gilles de la Tourette syndrome patients and family-members. Psychiatry Research. 2016;237:138–46.

10. Stern JS. Tourette’s syndrome and its borderland. Practical Neurology. 2018;18(4):262–70.

11. Mathews CA, Grados MA. Familiality of Tourette syndrome, obsessive-compulsive disorder, and attention-deficit/hyperactivity disorder: heritability analysis in a large sib-pair sample. J Am Acad Child Adolesc Psychiatry. 2011;50(1):46–54.

12. O’Rourke JA, Scharf JM, Yu D, Pauls DL. The genetics of Tourette syndrome: a review. J Psychosom Res. 2009;67(6):533–45.

13. Davis LK, Yu D, Keenan CL, Gamazon ER, Konkashbaev AI, Derks EM, et al. Partitioning the Heritability of Tourette Syndrome and Obsessive Compulsive Disorder Reveals Differences in Genetic Architecture. PLOS Genetics. 2013;9(10):e1003864.

14. Eapen V, Singer HS, Mathews CA, Martino D, Vermilion J, Cavanna AE, et al. Tourette syndrome. Nature Reviews Disease Primers. 2026;12(1):66.

15. Eddy CM, Cavanna AE. Tourette syndrome and obsessive compulsive disorder: Compulsivity along the continuum. Journal of Obsessive-Compulsive and Related Disorders. 2014;3(4):363–71.

16. Brander G, Kuja-Halkola R, Rosenqvist MA, Rück C, Serlachius E, Fernández de la Cruz L, et al. A population-based family clustering study of tic-related obsessive-compulsive disorder. Mol Psychiatry. 2021;26(4):1224–33.

17. Mathews CA, Nievergelt CM, Azzam A, Garrido H, Chavira DA, Wessel J, et al. Heritability and clinical features of multigenerational families with obsessive-compulsive disorder and hoarding. American Journal of Medical Genetics Part B: Neuropsychiatric Genetics. 2007;144B(2):174–82.

18. Leonard HL, Lenane MC, Swedo SE, Rettew DC, Gershon ES, Rapoport JL. Tics and Tourette’s disorder: a 2-to 7-year follow-up of 54 obsessive-compulsive children. Am J Psychiatry. 1992;149(9):1244–51.

19. Worbe Y, Mallet L, Golmard JL, Béhar C, Durif F, Jalenques I, et al. Repetitive behaviours in patients with Gilles de la Tourette syndrome: tics, compulsions, or both? PLoS One. 2010;5(9):e12959.

20. Di Vincenzo C, Demaria F, Bertoncini I, Menghini D, Antonietti A, Vicari S, et al. Pediatric obsessive–compulsive disorder as a developmental disorder of cognitive–emotional control: a transdiagnostic and family-integrated perspective. Frontiers in Psychiatry. 2026;Volume 16 -2025.

21. Sperling J. The Role of Intolerance of Uncertainty in Treatment for Pediatric Anxiety Disorders and Obsessive-Compulsive Disorder. Evidence-Based Practice in Child and Adolescent Mental Health. 2023;8(4):429–38.

22. Steinhoff MF, Sudit E, Fox NA, Tillman R, Herzberg MP, Barch DM, et al. Childhood behavioral inhibition and overcontrol: Risk for psychiatric and peer outcomes. Dev Psychol. 2026;62(6):1250–62.

23. Morand-Beaulieu S, Gagnon M, Leclerc JB. The role of behavioral inflexibility and impulsivity in explosive outbursts among youth with Tourette syndrome. European Child & Adolescent Psychiatry. 2026.

24. Britton JC, Rauch SL, Rosso IM, Killgore WDS, Price LM, Ragan J, et al. Cognitive Inflexibility and Frontal-Cortical Activation in Pediatric Obsessive-Compulsive Disorder. Journal of the American Academy of Child & Adolescent Psychiatry. 2010;49(9):944–53.

25. Johnson SE, Lawrence D, Perales F, Baxter J, Zubrick SR. Poverty, Parental Mental Health and Child/Adolescent Mental Disorders: Findings from a National Australian Survey. Child Indicators Research. 2019;12(3):963–88.

26. Andrea R, Darryl M, Michael G, Seeman MV. Parental psychiatric disorder: Distressed parents and their families, third edition 2015. 1–370 p.

27. van Santvoort F, Hosman CM, Janssens JM, van Doesum KT, Reupert A, van Loon LM. The Impact of Various Parental Mental Disorders on Children’s Diagnoses: A Systematic Review. Clin Child Fam Psychol Rev. 2015;18(4):281–99.

28. Hosman CMH, van Doesum KTM, van Santvoort F. Prevention of emotional problems and psychiatric risks in children of parents with a mental illness in the Netherlands: I. The scientific basis to a comprehensive approach. Australian e-Journal for the Advancement of Mental Health. 2009;8(3):250–63.

29. Wolicki SB, Bitsko RH, Cree RA, Danielson ML, Ko JY, Warner L, et al. Mental Health of Parents and Primary Caregivers by Sex and Associated Child Health Indicators. Adversity and Resilience Science. 2021;2(2):125–39.

30. Liao Z, Zhou M, Brikell I, Chang Z, Kuja-Halkola R, D’Onofrio BM, et al. Home environment conditions during childhood and psychosocial outcomes across three generations in Sweden: population based adoption-discordant sibling comparison study. BMJ. 2026;393:e087844.

31. Felitti VJ, Anda RF, Nordenberg D, Williamson DF, Spitz AM, Edwards V, et al. Relationship of Childhood Abuse and Household Dysfunction to Many of the Leading Causes of Death in Adults: The Adverse Childhood Experiences (ACE) Study. American Journal of Preventive Medicine. 1998;14(4):245–58.

32. Martins B, Taveira-Gomes T, Gomes JC, Vidal-Alves MJ, Magalhães T. Adverse childhood experiences and health outcomes: a 20-year real-world study. Front Med (Lausanne). 2024;11:1429137.

33. Wilcox HC, Grados M, Samuels J, Riddle MA, Bienvenu OJ, Pinto A, et al. The association between parental bonding and obsessive compulsive disorder in offspring at high familial risk. Journal of Affective Disorders. 2008;111(1):31–9.

34. Michlig JR, Kaugars AS. A scoping review of caregiver burden in caregivers of children with multiple conditions. J Pediatr Psychol. 2026;51(3):269–80.

35. Martins Caramelo G, Kern de Castro E, Almeida TC. Positive, adverse childhood experiences, and obsessive-compulsive symptoms: the mediation role of emotional dysregulation. Journal of Mental Health. 2026:1–12.

36. Lochner C, Alschuler DM, de Joode NT, de Mathis MA, Hezel DM, Sheshachala K, et al. Early adversity links more to transdiagnostic than obsessive-compulsive disorder (OCD)-specific features: Findings from a large multinational study. Comprehensive Psychiatry. 2026;148:152710.

37. Schoeder CE, Remer R. Perceived Social Support and Caregiver Strain in Caregivers of Children with Tourette’s Disorder. Journal of Child and Family Studies. 2007;16(6):888– 901.

38. Storch EA, Geffken GR, Merlo LJ, Jacob ML, Murphy TK, Goodman WK, et al. Family Accommodation in Pediatric Obsessive–Compulsive Disorder. Journal of Clinical Child & Adolescent Psychology. 2007;36(2):207–16.

39. Nestadt G, Samuels J, Riddle M, Bienvenu OJ, 3rd, Liang KY, LaBuda M, et al. A family study of obsessive-compulsive disorder. Arch Gen Psychiatry. 2000;57(4):358–63.

40. Pauls DL, Alsobrook JP, 2nd, Goodman W, Rasmussen S, Leckman JF. A family study of obsessive-compulsive disorder. Am J Psychiatry. 1995;152(1):76–84.

41. Price RA, Kidd KK, Cohen DJ, Pauls DL, Leckman JF. A twin study of Tourette syndrome. Arch Gen Psychiatry. 1985;42(8):815–20.

42. Jonnal AH, Gardner CO, Prescott CA, Kendler KS. Obsessive and compulsive symptoms in a general population sample of female twins. Am J Med Genet. 2000;96(6):791–6.

43. van Grootheest DS, Cath DC, Beekman AT, Boomsma DI. Twin studies on obsessive-compulsive disorder: a review. Twin Res Hum Genet. 2005;8(5):450–8.

44. Pauls DL. The genetics of obsessive-compulsive disorder: a review. Dialogues Clin Neurosci. 2010;12(2):149–63.

45. Brakoulias V, Starcevic V, Martin A, Berle D, Milicevic D, Viswasam K. The familiality of specific symptoms of obsessive-compulsive disorder. Psychiatry Res. 2016;239:315–9.

46. Khoodoruth MAS, Ahammad F, Khan YS, Mohammad F. The shared genetic risk factors between Tourette syndrome and obsessive-compulsive disorder. Front Neurol. 2023;14:1283572.

47. Atilan Fedai U, Baziki Cetin S. New Inflammation Markers in Patients with Obsessive–Compulsive Disorder. Bratislava Medical Journal. 2025;126(10):2680–7.

48. Herdi O, Sayar-Akaslan D, İlhan RS, Çolak B, Duman B. Associations Between Subclinical Inflammatory Markers and OCD: A Retrospective Study. Psychiatry Research. 2020;290:113065.

49. Takahashi N, Kato H, Nawa Y, Ogawa S, Tsuchiya KJ, Okada T. The role of inflammation in the development of tic symptoms in subjects with ADHD. Brain, Behavior, & Immunity -Health. 2025;45:100981.

50. Eapen V, Pauls DL, Robertson MM. Evidence for Autosomal Dominant Transmission in Tourette’s Syndrome: United Kingdom Cohort Study. British Journal of Psychiatry. 1993;162(5):593–6.

51. Foa EB, Kozak MJ, Salkovskis PM, Coles ME, Amir N. The validation of a new obsessive–compulsive disorder scale: The Obsessive–Compulsive Inventory. American Psychological Association; 1998. p. 206–14.

52. Zanarini MC, Vujanovic AA, Parachini EA, Boulanger JL, Frankenburg FR, Hennen J. A screening measure for BPD: the McLean Screening Instrument for Borderline Personality Disorder (MSI-BPD). J Pers Disord. 2003;17(6):568–73.

53. Allison C, Auyeung B, Baron-Cohen S. Toward brief “Red Flags” for autism screening: The Short Autism Spectrum Quotient and the Short Quantitative Checklist for Autism in toddlers in 1,000 cases and 3,000 controls [corrected]. J Am Acad Child Adolesc Psychiatry. 2012;51(2):202–12.e7.

54. Kessler RC, Adler L, Ames M, Demler O, Faraone S, Hiripi E, et al. The World Health Organization Adult ADHD Self-Report Scale (ASRS): a short screening scale for use in the general population. Psychol Med. 2005;35(2):245–56.

55. Fok CC, Allen J, Henry D. The brief family relationship scale: a brief measure of the relationship dimension in family functioning. Assessment. 2014;21(1):67–72.

56. Kessler RC, Andrews G, Colpe LJ, Hiripi E, Mroczek DK, Normand SL, et al. Short screening scales to monitor population prevalences and trends in non-specific psychological distress. Psychol Med. 2002;32(6):959–76.

57. Baron IS. Behavior rating inventory of executive function. Child Neuropsychol. 2000;6(3):235–8.

58. The Cognitive Flexibility Inventory: Instrument development and estimates of reliability and validity [press release]. Germany: Springer 2010.

59. Strang JF, Anthony LG, Yerys BE, Hardy KK, Wallace GL, Armour AC, et al. The Flexibility Scale: Development and Preliminary Validation of a Cognitive Flexibility Measure in Children with Autism Spectrum Disorders. Journal of Autism and Developmental Disorders. 2017;47(8):2502–18.

60. Masi A, Azim SI, Lam-Cassettari C, Dadds M, Mendoza Diaz A, Henry G, et al. Co-Design of a Neurodevelopment Assessment Scale: A Study Protocol. Int J Environ Res Public Health. 2021;18(23).

61. Uher R, Heyman I, Turner CM, Shafran R. Self-, parent-report and interview measures of obsessive-compulsive disorder in children and adolescents. J Anxiety Disord. 2008;22(6):979–90.

62. Zakeri LR. ADHD Rating Scale-5 for Children and Adolescents: Checklists, Norms, and Clinical Interpretation. School Social Work Journal. 2017;42(1):79–80.

63. Snow D. Social Communication Questionnaire. 2013. p. 2893–5.

64. Steinberg T, Harush A, Barnea M, Dar R, Piacentini J, Woods D, et al. Beliefs About Tics Scale. Comprehensive Psychiatry.

65. Gross JJ, John OP. Emotion regulation questionnaire. Journal of personality and social psychology. 2012.

66. Tolin, D. F., Gilliam, C., Wootton, B. M., Bowe, W., Bragdon, L. B., Davis, E., Hannan, S. E., Steinman, S. A., Worden, B., & Hallion, L. S. (2018). Psychometric properties of a structured diagnostic interview for DSM-5 anxiety, mood, and obsessive-compulsive and related disorders. Assessment, 25(1), 3–13.

67. Goodman WK, Price LH, Rasmussen SA, Mazure C, Delgado P, Heninger GR, et al. The Yale-Brown Obsessive Compulsive Scale. II. Validity. Arch Gen Psychiatry. 1989;46(11):1012–6.

68. Leckman JF, Riddle MA, Hardin MT, Ort SI, Swartz KL, Stevenson J, et al. The Yale Global Tic Severity Scale: Initial Testing of a Clinician-Rated Scale of Tic Severity. Journal of the American Academy of Child & Adolescent Psychiatry. 1989;28(4):566–73.

69. Brakoulias V, Starcevic V, Milicevic D, Hannan A, Viswasam K, Brown C. The Nepean Belief Scale: preliminary reliability and validity in obsessive–compulsive disorder. International Journal of Psychiatry in Clinical Practice. 2018;22(2):84–8.

70. Sheehan DV, Harnett-Sheehan K, Raj BA. The measurement of disability. Int Clin Psychopharmacol. 1996;11 Suppl 3:89–95.

71. Busner J, Targum SD. The clinical global impressions scale: applying a research tool in clinical practice. Psychiatry (Edgmont). 2007;4(7):28–37.

72. Tissue AD, Hawes DJ, Lechowicz ME, Dadds MR. Reliability and validity of the DSM-5 Diagnostic Interview Schedule for Children, Adolescents, and Parents-5 in externalizing disorders and common comorbidities. Clin Child Psychol Psychiatry. 2022;27(3):870–81.

73. Scahill L, Riddle MA, McSwiggin-Hardin M, Ort SI, King RA, Goodman WK, et al. Children’s Yale-Brown Obsessive Compulsive Scale: reliability and validity. J Am Acad Child Adolesc Psychiatry. 1997;36(6):844–52.

74. Shaffer D, Gould MS, Brasic J, Ambrosini P, Fisher P, Bird H, et al. A children’s global assessment scale (CGAS). Arch Gen Psychiatry. 1983;40(11):1228–31.

75. Verbruggen F, Logan GD, Stevens MA. STOP-IT: Windows executable software for the stop-signal paradigm. Behav Res Methods. 2008;40(2):479–83.

76. Ratheesh A, Cotton SM, Davey CG, Adams S, Bechdolf A, Macneil C, et al. Ethical considerations in preventive interventions for bipolar disorder. Early Interv Psychiatry. 2017;11(2):104–12.

77. Ries NM, LeGrandeur J, Caulfield T. Handling ethical, legal and social issues in birth cohort studies involving genetic research: responses from studies in six countries. BMC Med Ethics. 2010;11:4.

78. Hasking P, Tatnell RC, Martin G. Adolescents’ reactions to participating in ethically sensitive research: a prospective self-report study. Child Adolesc Psychiatry Ment Health. 2015;9:39.

